# Orthogonal Validation Fails to Confirm XIST-Associated Autoantibodies in Female-Predominant Autoimmune Diseases

**DOI:** 10.64898/2026.12.15.26370462

**Authors:** Peter D. Burbelo, Iago Pinal-Fernandez, Maria Casal-Dominguez, Andreu Fernandez-Codina, Jose Cesar Milisenda, Mariana J. Kaplan, Julio A. Huapaya, Mesra Ebadi, Rohit Aggarwal, Chester V. Oddis, Siamak Moghadam-Kia, Madeleine Salem, Pavel P. Khil, Christopher M. Bartley, Janet Pope, Blake M. Warner, Andrew L. Mammen, John A. Chiorini

**Author notes:** **Correspondence:** Peter D. Burbelo, Ph.D., Adeno-Associated Virus Biology Section, National Institute of Dental and Craniofacial Research, 10 Center Drive, Bldg 10, Room 1A-01, Bethesda, MD 20892. or Iago Pinal-Fernandez, M.D., Ph.D., Ph.D., Muscle Disease Section, National Institute of Arthritis and Musculoskeletal and Skin Diseases, National Institutes of Health, Room 1141, Building 50, Room 1141, Bethesda, MD 20892. Contributed equally as first author (Peter D. Burbelo, Iago Pinal-Fernandez). Contributed equally as last author (Andrew L. Mammen, John A. Chiorini).

## Abstract

Independent replication in separate cohorts using orthogonal immunoassay platforms is essential to establish the clinical validity of newly proposed autoantibody targets. A recent suspension bead array identified putative autoantigens from the XIST ribonucleoprotein complex, reportedly enriched in dermatomyositis (DM), lupus (SLE), and systemic sclerosis (SSc), suggesting novel targets in female-predominant autoimmune disease. To assess reproducibility, we tested autoantibodies to established autoantigens and 11 reported XIST-associated proteins by Luciferase Immunoprecipitation Systems (LIPS) in cohorts of DM, SLE, SSc, and Sjögren’s disease. We could not replicate unexpected peptide-array findings, including TOP1/Scl-70 in DM, SAE1 in SLE, and TRIM33/TIF1γ and AARS1/PL-12 in SLE and SSc. None of the 11 XIST-associated proteins showed significant seroreactivity by LIPS, nor did HuProt or a published SSc wet-array dataset show reproducible enrichment. These findings do not support broad seroreactivity against the reported XIST autoantibodies, underscoring the need for antigen-specific validation before treating such reactivities as disease biomarkers.

## Introduction

Several systemic rheumatic autoimmune diseases, including systemic lupus erythematosus (SLE), systemic sclerosis (SSc), idiopathic inflammatory myopathies (IIM), and Sjögren’s disease (SjD), exhibit a striking female predominance, with disease prevalence often ranging from four- to ten-fold higher in women than in men.^1,2^ These disorders are characterized by well-established disease-associated autoantibodies that aid diagnosis, predict future disease onset, and, in some cases, contribute directly to pathogenesis.^3,4^ Multiple mechanisms have been proposed to explain the marked female predominance of these diseases, including the effects of sex hormones, environmental exposures, the microbiome, and X chromosome–associated factors.^1^

Among X chromosome–associated mechanisms, XIST, a long noncoding RNA required for X-chromosome inactivation has emerged as an intriguing candidate.^5^ In addition to mediating X-chromosome silencing, XIST functions as a molecular scaffold that interacts with numerous proteins ^6,7^, raising the possibility that it may contribute to female-biased autoimmunity^8^, a hypothesis that has attracted considerable attention in both the scientific literature ^9,10^ and the popular media. Supporting this hypothesis, a suspension bead array–based screening study reported autoantibodies against several previously unrecognized XIST-associated proteins in patients with dermatomyositis (DM), SLE, and SSc.^8^ These putative autoantigens included DDX39B, HMGB1, HNRNPK, PTBP2, SAFB, TRIM33, RNF40, XPO5, and HNRNPUL2, which were reported to exhibit shared seroreactivity across multiple female-predominant autoimmune diseases.

Given the potential mechanistic implications of these findings for understanding sex-biased autoimmunity and identifying novel biomarkers, independent replication is essential.^11,12^ Discovery studies are particularly susceptible to platform- and antigen-dependent variability, including differences in antigen source, protein or peptide conformation, epitope accessibility, post-translational modification, assay sensitivity, and nonspecific binding.^13^ Although high-throughput discovery approaches, including protein arrays, peptide arrays, and phage immunoprecipitation sequencing (PhIP-Seq), have greatly expanded the ability to profile autoantibody repertoires at scale^14,15^, candidate autoantibodies identified by these platforms require rigorous orthogonal independent validation to establish reproducible disease association and tractable clinically relevant biomarkers.^16^ The broad XIST-associated autoantibody profile reported previously has not yet been comprehensively validated using independent cohorts and orthogonal immunoassays.

To independently evaluate the reproducibility of the reported XIST-associated autoantibodies, we employed the luciferase immunoprecipitation systems (LIPS), a highly sensitive and specific fluid-phase immunoassay platform that measures antibody binding to recombinant proteins in solution.^17^ Unlike peptide arrays and PhIP-Seq, which primarily detect antibodies recognizing linear epitopes, LIPS uses full-length or large recombinant proteins in solution enabling sensitive detection of both linear and conformational epitopes while maintaining very low levels of nonspecific binding.^17,18^ Because different platforms may preferentially detect distinct epitopes or antigen conformations, we considered LIPS well suited for assessing reproducibility of the original findings. LIPS has been widely applied to autoantibody profiling and biomarker discovery ^17,19–21^ and has demonstrated strong performance for multiple established autoantibodies, including those relevant to inflammatory myopathies ^22^ and type 1 diabetes.^23,24^ Using LIPS, we examined established autoantibody specificities and reported XIST-associated proteins in independent cohorts of female-predominant autoimmune diseases to determine whether these findings could be reproduced. We further evaluated XIST-associated reactivities using an independent human proteome array in myositis and analyzed a published SSc wet-protein-array dataset to determine whether the reported serologic associations were reproducible across additional assay platforms.

## RESULTS

### Cohort of Autoimmune Patients

We studied a cohort of patients with well-established autoimmune diseases, including DM, SLE, SSc and SjD. All patients met established diagnostic criteria for their respective diseases. Most of the cases were female: 71% (12/17), 95% (18/19), 90% (17/19) and 93% (13/14) in the DM, SLE, SSc and SjD groups, respectively.

### Assessment of Established Autoantibody Reactivities

Dou et al. presented suspension bead array autoantibody data using volcano plots and scatter plots to compare baseline autoantibody reactivities between healthy blood donors and patients with several autoimmune diseases.^8^ The plots graphed log10-transformed p-values against median absolute deviation (MAD) values to identify disease-associated autoantibody responses. Examination of the reported autoantibody seropositivity revealed several unexpected disease associations that were inconsistent with well-established autoantibody specificities. Notably, TRIM33/TIF1γ autoantibodies, which are strongly associated with DM ^25^, were reported as the most highly enriched autoantibody reactivity in SLE and as the top seropositive protein in SSc. Similarly, anti-TOP1/SCL70 autoantibodies, a hallmark serologic marker of diffuse cutaneous SSc ^26^, were identified as highly enriched in DM. SAE1 autoantibodies, which are relatively uncommon and highly specific for a subset of patients with DM ^27^, were also reported in SLE. In addition, AARS1/PL-12 autoantibodies were reported as highly seropositive in both SLE and SSc, despite their well-established association with antisynthetase syndrome in myositis and interstitial lung disease.^28^ Other extremely rare antisynthetase autoantibodies, including YARS1 and FARSB, were likewise reported among the most enriched autoantibody reactivities in DM. Collectively, these observations raised concerns regarding the specificity of several reported autoantibody associations, particularly given the well-established disease specificity of many of these autoantibodies.

To determine whether the reported associations of established autoantibodies could be confirmed using an orthogonal assay platform, we assessed autoantibody reactivities by LIPS. Additional positive-control patient samples were included for rare autoantibodies to verify assay performance. As expected, Ro52 autoantibodies were detected at approximately 100-fold higher levels in a subset of patients (i.e. 10% to 60% prevalence) across all four autoimmune diseases, with the highest prevalence in SjD (**Fig. 1A**). U1-70K autoantibodies showed the expected strong and preferential reactivity in patients with SLE (**Fig. 1B**), whereas TOP1/SCL70 autoantibodies were exclusively detected in SSc (**Fig. 1C**). SAE1 autoantibodies were detected in the two known positive control patients with IIM, but not in the autoimmune cohorts (**Fig. 1D**). PL-12/AARS1 autoantibodies were also detected in positive-control samples, with only one low-level positive result in SLE (5% seropositivity prevalence) (**Fig. 1E**). Finally, TRIM33/TIF1γ autoantibodies were detected exclusively and uniformly in DM patients in concordance with the line-blot detection of these autoantibodies (**Fig. 1F**). Together, these LIPS results did not reproduce several of the peptide-array associations reported for established autoantigens in DM, SLE, and SSc.

**Figure 1.**
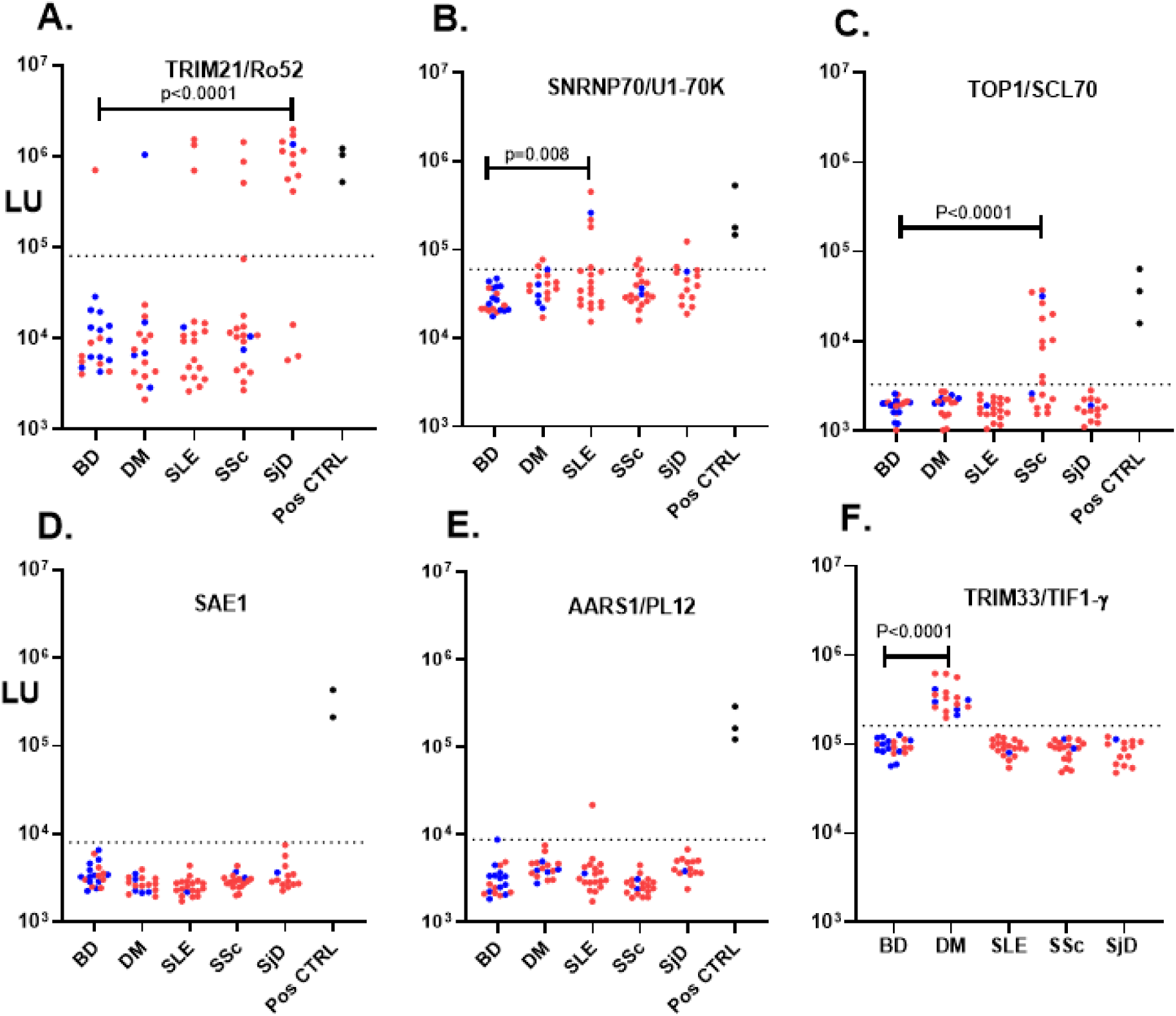
LIPS detection of established autoantibodies in the cohort. Autoantibody levels were determined by LIPS against six autoantigens including (A.) TRIM21/Ro52, (B.) SNRNP70/U1-70K, (C.) TOP1/SCL70, (D.) SAE1, (E.) AARS1/PL12 and (F.) TRIM33/TIF1-γ. Each dot represents a serum sample from a female (red) or male (blue) blood donor (BD), DM, SLE, SSc and SjD patient. Additional known patient seropositive controls were tested in parallel to confirm performance of the LIPS assay. Autoantibody levels are expressed as light units (LU) and plotted on a log10 scale. Dashed lines indicate the cutoff values for seropositivity, defined as the mean plus 3 standard deviations of the blood donor controls. Only statistically significant differences in autoantibody prevalence in the different patient groups versus blood donors (determined by Fischer Exact test) are shown.

### Seropositivity of Newly Reported Highly Immunoreactive XIST-associated Proteins

We next evaluated several of the most robust newly reported seropositive XIST-associated candidate autoantigens. These autoantigens included the finding that ZFR was reported as the strongest autoantibody signal in SSc and was the third-highest seropositive protein in SLE. Additionally, RALY and CCAR2 autoantibodies were reported as showing the highest seropositivity in DM. Using LIPS, we assessed autoantibody reactivity against ZFR, RALY, and CCAR2 using either full-length proteins or large protein fragments that overlapped the amino acid regions identified by suspension bead array screening. LIPS testing did not detect seropositivity against ZFR (**Fig. 2A**), RALY (**Fig. 2B**), or either the N-terminal (**Fig. 2C**) or C-terminal fragment of CCAR2 in any disease group (data not shown). Given that CCAR2 is a distant paralog of CCAR1 and shares 54% identity with CCAR1 across a 100-amino-acid N-terminal region, and that CCAR1 is a previously described autoantigen in patients with TIF1γ-positive DM ^29,30^, we also tested an N-terminal CCAR1 fragment by LIPS. In contrast to CCAR2, CCAR1 autoantibodies were detected in 53% of the DM subjects and were not enriched in woman compared to men (**Fig. 2D**). Thus, LIPS confirmed previously described CCAR1 seropositivity in DM, but was unable to validate ZFR, RALY, and CCAR2 as useful autoantibody targets in any of the disease groups.

**Figure 2.**
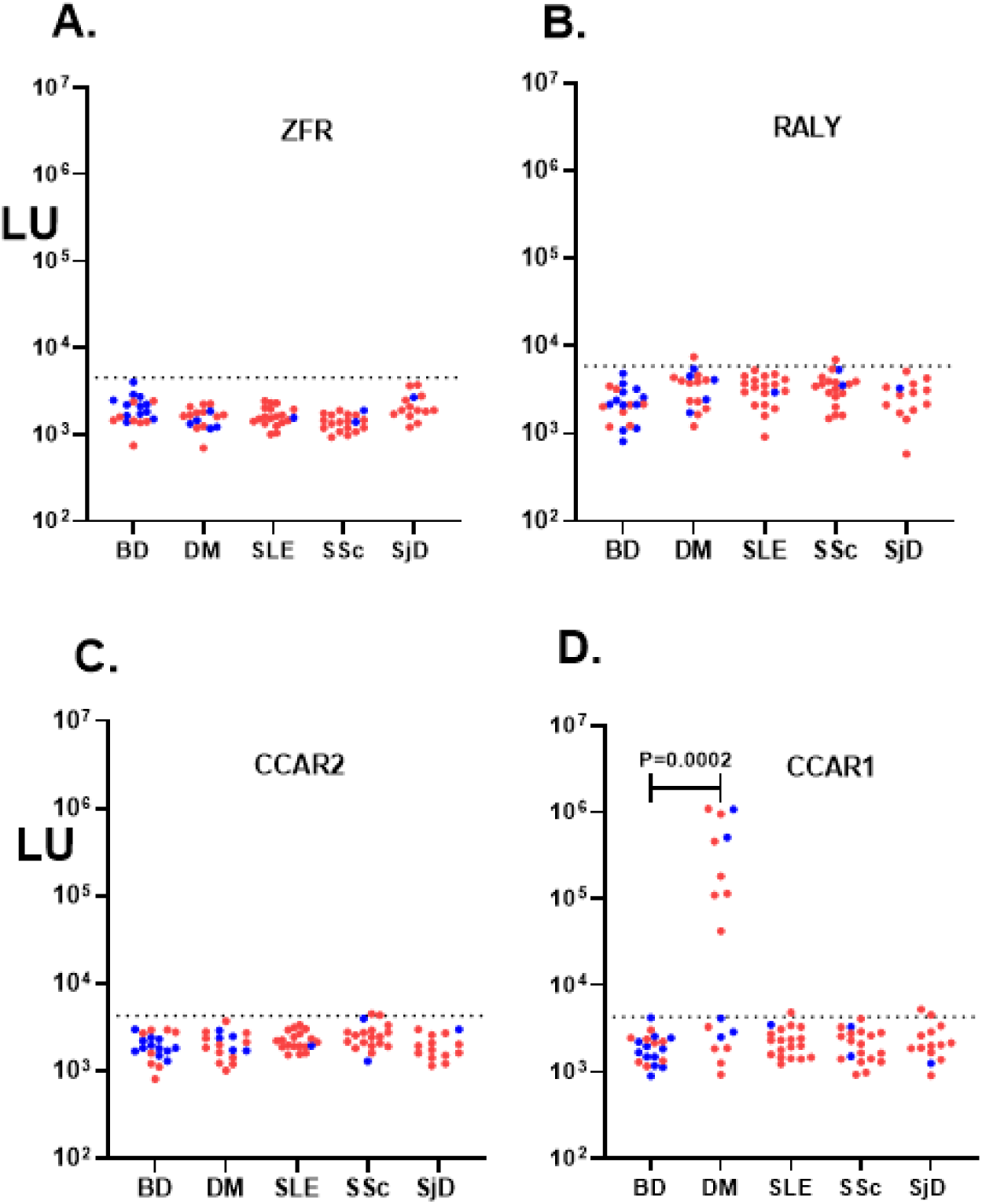
Failure to detect autoantibodies against three seropositive XIST-associated proteins identified as strong positives by suspension bead array screening. Autoantibody levels were measured by LIPS assays against (A.) ZFR, (B.) RALY, and (C.) CCAR2 and (D.) CCAR1, a non-XIST-associated protein previously identified as an autoantigen in DM ^29,30^. Each dot represents a serum sample from a female (red) or male (blue) BD, DM, SLE, SSc and SjD patient. Autoantibody levels are expressed as light units (LU) and plotted on a log10 scale. Dashed lines indicate the cutoff values for seropositivity, defined as the mean plus 3 standard deviations of the blood donor controls. Only statistically significant differences in autoantibody prevalence in the different patient groups versus blood donors (determined by Fischer Exact test) are shown.

### Lack of Evidence of Autoantibody Seropositivity Against the Eight XIST Protein Panel

Dou et al. also reported a core panel of eight XIST-associated proteins (DDX39B, HMGB1, HNRPK, HNRNPUL2, PTBP2, RNF40, SAFB, and XPO5) as shared novel autoantibodies targets in DM, SLE, and SSc.^8^ To evaluate these findings, we generated LIPS assays for each of these candidate autoantigens. To maximize detection of potential immunoreactive epitopes, four of the eight antigens were expressed as full-length proteins DDX39B (**Fig. 3A**), HMGB1 (**Fig. 3B**), HNRPK (**Fig. 3C**), and PTBP2 (**Fig. 3D**). While DDX39B, HNRNPK, PTBP2 showed no statistically significant autoantibody responses in the autoimmune groups, a few very low positives values just above the cut-off were seen for HMGB1 in DM group (**Fig. 3B**) but were not statistically significant. For the larger proteins, we tested protein fragments overlapping the regions reported by peptide-array screening. These included HNRNPUL2 (**Fig. 3E**), RNF40 (**Fig. 3F**), and SAFB (**Fig. 3G**) and demonstrated a few samples as very weakly seropositive in some of the disease groups but at a low frequency (6-9%). For XPO5, two large protein fragments corresponding approximately to the N-terminal (**Fig. 3H**) and C-terminal (**Supplemental Fig. 1**) were tested and were both seronegative. Together, these findings did not reproduce the reported shared autoantibody reactivity against the eight reported core XIST-associated proteins.

**Figure. 3.**
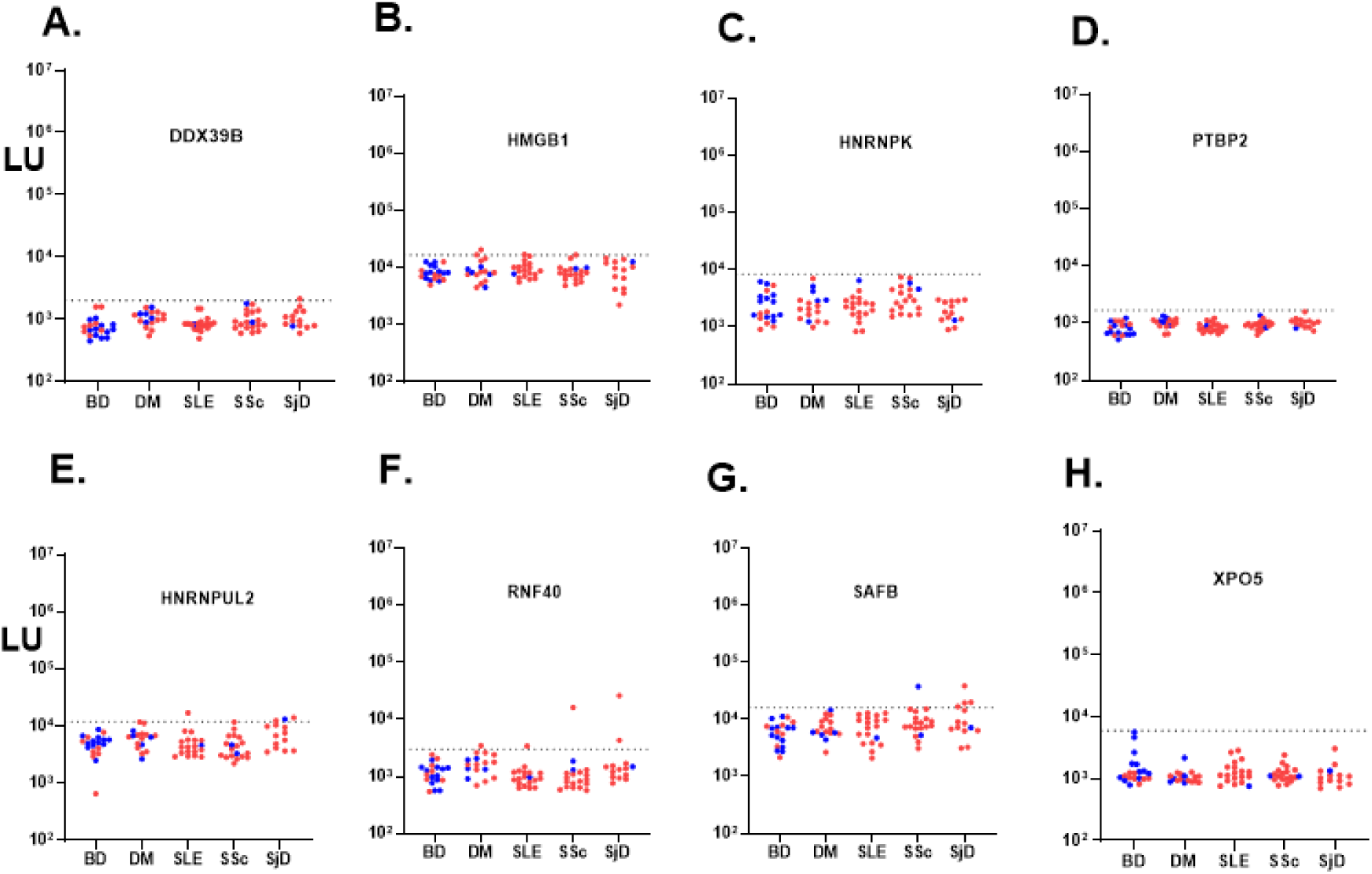
LIPS evaluation of the reported shared XIST-associated seropositive protein panel. Eight XIST-associated proteins showing reported shared seropositivity between DM, SLE and SSc were also evaluated. Using either full-length or protein fragments, the eight targets were tested by LIPS, including (**A.**) DDX39B, (**B.)** HMGB1, (**C**.) HNRNPK, (**D**.) PTBP2 (**E.)** HNRNPUL2, (**F.**) RNF40, (**G.**) SAFB and (**H.**) XPO5-C-terminus. Autoantibody levels are expressed as light units (LU) and plotted on a log10 scale. Dashed lines indicate the cutoff values for seropositivity, defined as the mean plus 3 standard deviations of the blood donor controls. Only statistically significant differences in autoantibody prevalence in the different patient groups versus blood donors (determined by Fischer Exact test) are shown.

### Proteome-Wide Analysis of XIST-Seropositivity Using Whole Protein Microarrays

To further explore our seronegative findings with XIST proteins, we performed HuProt human protein microarray analysis in 28 IIM patient samples positive for myositis autoantibodies (**Fig. 4**). Except for anti-NXP2 autoantibodies, which were not detected in the HuProt platform, all other myositis autoantibody specificities were identified in the corresponding patient samples and were absent in disease comparator groups (**Fig. 4A**). In contrast, the XIST-associated proteins represented on the HuProt array showed little to no seroreactivity across the samples. The only exception was RNF40, which demonstrated reactivity in a subset of samples, consistent with the findings obtained using LIPS (**Fig. 4B**).

**Fig. 4.**
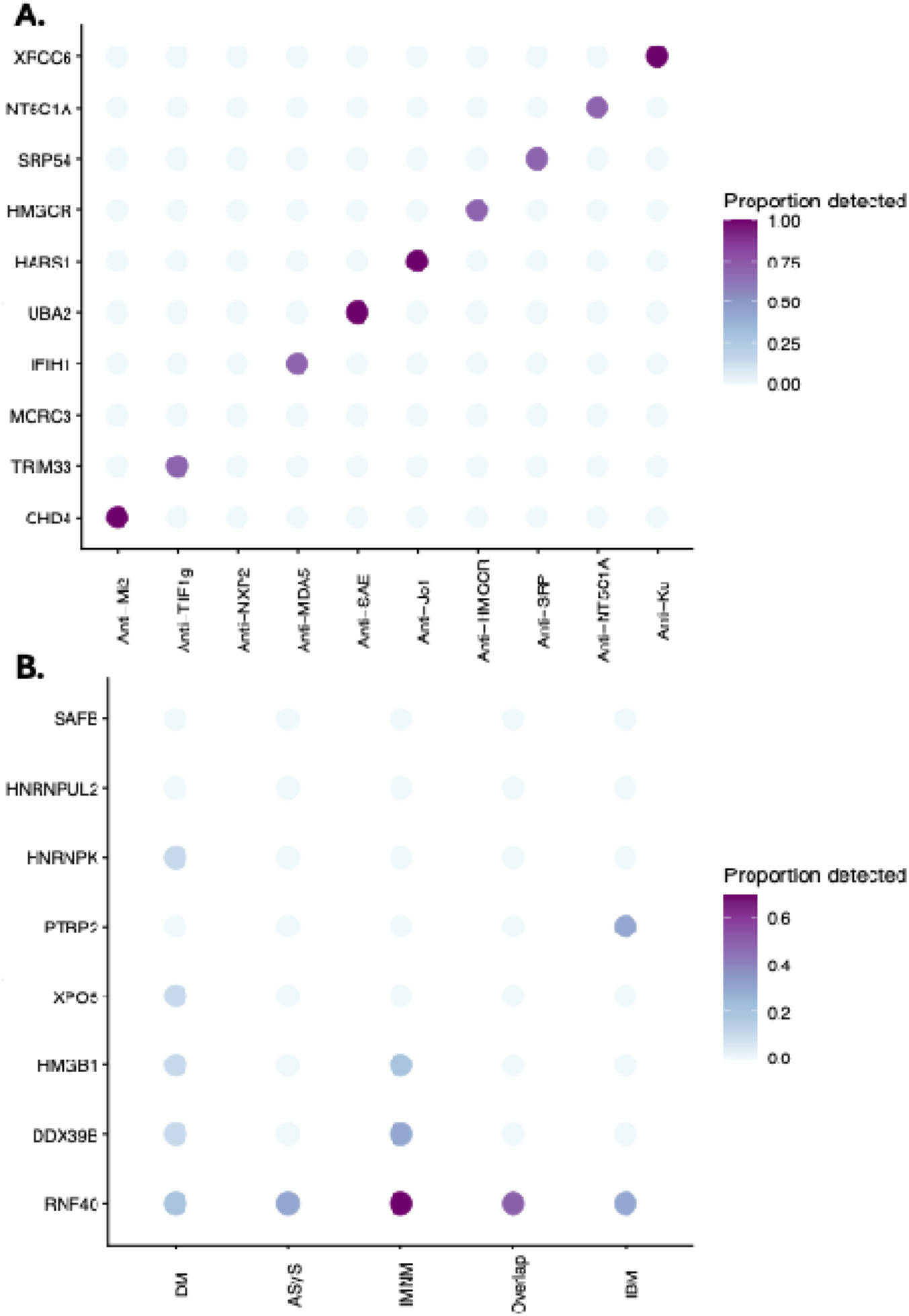
Detection of myositis autoantibodies and autoantibodies against XIST-associated proteins in IIM patients with myositis. (A) Detection of myositis autoantibodies and (B) autoantibodies against XIST-associated proteins in patients positive for distinct myositis autoantibodies. With the exception of anti-NXP2, which was not detected using this platform, each myositis-specific autoantibody was detected in its corresponding patient group. In contrast, most autoantibodies against XIST-associated proteins were absent across patient samples. RNF40 was the only exception, showing weak reactivity in a subset of patients, consistent with findings obtained by LIPS.

### Published Protein Array Autoantibody Data Do Not Support Novel XIST-Associated Proteins as Autoantibody Targets

As a third independent approach to evaluate our autoantibody findings, we analyzed a publicly available large-scale SSc autoantibody dataset generated using a highly sensitive wet protein array platform that used autoantigens produced by *in vitro* transcription/translation. This platform comprises 13,455 full-length proteins and has been validated for detecting autoantibodies across multiple autoimmune diseases.^31^ Analysis of the dataset derived from a cohort of 45 SSc patients (91% female) demonstrated robust detection of numerous established autoantibodies^31^, many of which were further, independently validated by ELISA. Among the 12 highly seropositive XIST-associated proteins ^8^, only two (XPO5 and HNRNPUL2) were not represented on the wet array. The wet array robustly detected many established SSc autoantibodies including POLR3K and CENPB (**Table 1**), as well as other established targets including Ro60, CENPA ^32,33^, and recently identified autoantibodies against TAF4.^34^ Comparison of the wet array and the suspension bead array datasets showed that both platforms successfully detected classic SSc autoantibodies, including TOP1, POLR3C, and hnRNP70 (**Table 1**). However, there were noteworthy differences between the two platforms. Ro52 was among the most enriched autoantibodies identified by the wet array (**Table 1**), yet it was absent among the top 17 suspension bead array targets. In contrast, ZFR was the highest-ranked autoantigen in the suspension bead array dataset. Despite identifying approximately 3,029 statistically enriched proteins, the wet array did not detect seropositivity against TRIM33/TIF1-γ or six of the shared XIST-associated proteins represented on the platform (**Table 1**). Furthermore, ZFR, the most enriched XIST-associated protein identified by the suspension bead array in SSc demonstrated no significant seroreactivity by the wet array (**Table 1**). Similarly, two other proteins, XRN2 and WAC, also did not demonstrate significant seroreactivity in the wet array SSc dataset (**Table 1**). Collectively, these findings indicate that an independent, highly sensitive wet protein array platform failed to detect seropositivity against TRIM33, six additional XIST-associated proteins shared between platforms, or two other XIST-associated proteins highlighted by the suspension bead array study. These results therefore also do not support the proposed association of XIST-related proteins with autoantibody responses in SSc.

**Table 1.**
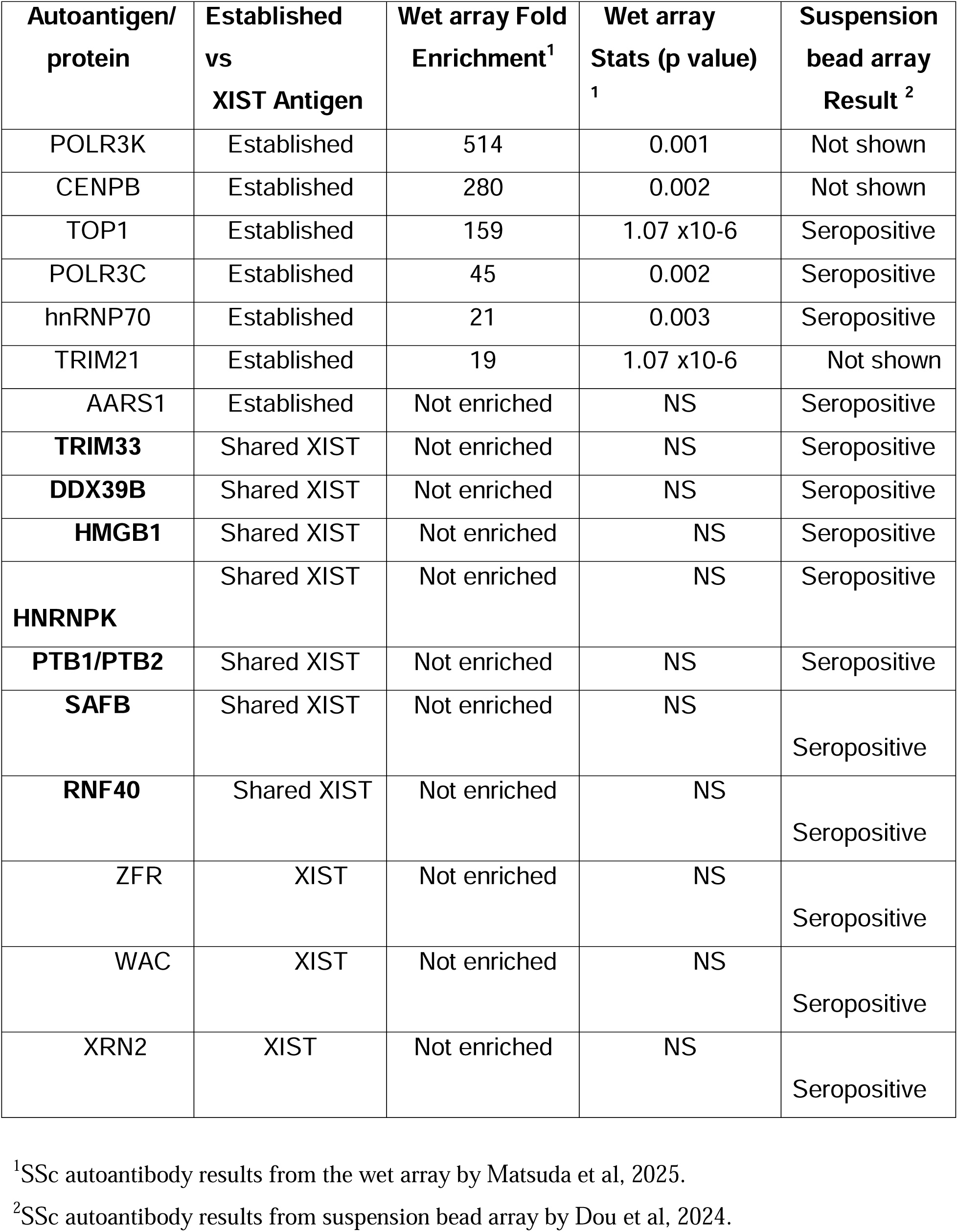
Orthogonal Validation by Wet Array Does Not Support Reported XIST-Associated Autoantibodies in SSc.

## Discussion

In this study, we evaluated the seropositivity of newly proposed XIST-associated autoantigens in cohorts of patients with DM, SLE, SSc, and SjD. Because several of these proteins were previously reported to exhibit seropositivity signals exceeding those of established autoantigens ^8^, they would be expected to represent broadly useful autoantibody biomarkers. However, none of the 11 reported XIST-associated autoantigens tested in our study demonstrated significant seropositivity in any of these female-predominant autoimmune diseases. Although a few proteins showed weak immunoreactivity, these responses occurred at low frequencies and would be unlikely to have clinical utility as biomarkers. We further extended our analysis to SjD, one of the most strongly female-predominant autoimmune diseases and again found no evidence of autoantibodies directed against the XIST-associated proteins. These LIPS results are consistent with a recent HuProt array screen of 19,500 proteins that failed to identify any of the proposed XIST-associated proteins as novel autoantibody targets in SjD.^35^ Overall, our findings do not support the conclusion that these XIST-associated proteins represent clinically meaningful autoantibody biomarkers or major antigenic targets in female-predominant autoimmune diseases.

Additional concerns regarding the suspension bead array findings are evident from the performance of the platform when evaluating well-established autoantibody targets. For example, TRIM33/TIF1γ reactivity was reported at unexpectedly high frequencies in patients with SLE and SSc. However, these findings could not be reproduced and are inconsistent with the established disease specificity of anti-TIF1γ/TRIM33 autoantibodies, which are strongly associated with DM but not with SLE or SSc.^36^ Likewise, the suspension bead array detected SCL70 autoantibodies in DM, a result that could not be reproduced from our LIPS testing and is not a reported autoantibody in DM.^37^ Similarly, the reported presence of SAE1 autoantibodies in SLE was not reproducible and is inconsistent with previous studies demonstrating that anti-SAE1 autoantibodies are found almost exclusively in DM.^27^ Collectively, this discordance for well-established autoantigens raises significant concerns about the suspension bead array platform and suggests that a substantial proportion of the observed reactivities, including many of the newly proposed autoantibody targets, may represent false-positive signals.

Two additional, independent platforms reinforced this conclusion. HuProt profiling of samples positive for inflammatory myopathy autoantibodies and analysis of a published wet-protein-array dataset in SSc both failed to validate any of the proposed XIST-associated proteins as *bona fide* autoantigen targets and later did not find evidence of TRIM33/TIF1γ autoantibodies in SSc, further undermining confidence in the original peptide-array findings.

The most likely explanation for these discrepant findings relates to the methodological approach used by Dou et al., which relied on unvalidated and potentially uninformative polypeptides (25–150 amino acids) immobilized on a solid-phase protein array to evaluate autoantibody responses.^8^ The peptides selected for the array were based on data from the Human Protein Atlas (https://www.proteinatlas.org/), in which such polypeptides are primarily designed for generating antibody probes and there is no empirical evidence they are useful for evaluating autoantibody responses in humans. Moreover, it is possible that non-specific binding of autoantibodies by ionic and hydrophobic peptides creates these false signals. Compared with immunoprecipitation assays using full-length proteins, short peptides generally lack the sensitivity and specificity required for clinical autoantibody detection. Fluid-phase immunoassays such as LIPS typically provide superior diagnostic performance because they can detect both linear and conformational epitopes. Even line blot assays, such as those used for AARS1/PL12, are known to have suboptimal diagnostic performance compared to LIPS for certain autoantibodies.^22^ The limited sensitivity of the suspension bead array approach is highlighted by the fact that the Ro52 antigen, one of the most common and clinically important autoantigens in SSc^32^, was represented by only a single 25-amino-acid peptide, likely resulting in the less pronounced Ro52 autoantibody signal reported in SSc. This finding raises concerns regarding both the sensitivity and quantitative reliability of the assay platform.

Another important limitation of the study by Dou et al.^8^ is the very small number patients with DM examined, with only four cases included. One protein reported as a target in DM, CCAR2, was of particular interest because of its weak homology to CCAR1, a previously established autoantigen in DM.^29,30^ However, side-by-side testing of both proteins by LIPS demonstrated reactivity exclusively against CCAR1, with no evidence of even weak humoral responses to CCAR2. Particularly striking was the reported co-positivity for autoantibodies against FARSB/Zo and YARS1/Ha in all four patients with DM; this is highly unusual and inconsistent with the existing literature, where both autoantibodies are exceedingly rare and are not typically found together. These observations further raise the possibility that the reported signals represent false-positive reactivities generated by the suspension bead array platform.

In conclusion, our analysis with three orthogonal immunoassay platforms, LIPS, HuProt and wet antigen arrays, does not support the hypothesis that XIST-associated proteins represent major autoantigenic targets in female-predominant autoimmune diseases. More broadly, our findings do not support a mechanistic role for the proposed XIST protein complex in explaining the increased prevalence of autoimmunity and autoantibody production observed in women.

## Data Availability

All data produced in the present work are contained in the manuscript

## Acknowledgments and Disclaimer

This research was supported by the Intramural Research Program (Z01 DE00695, ZIA AR041203, ZIAAR041199, ZIA MH002982 and ZIA DE000704) of the National Institutes of Health (NIH). The contributions of the NIH authors are considered Works of the United States Government. The findings and conclusions presented in this paper are those of the authors and do not necessarily reflect the views of the NIH or the U.S. Department of Health and Human Services.

## Author Contributions

Conceptualization, P.D.B., I.P.-F., and A.L.M.; Methodology and investigation, P.D.B., I.P.-F., M.C.-D., A.F.-C., J.C.M., M.J.K., J.A.H., M.E., R.A., C.V.O., S.M.-K., M.S., P.P.K., C.M.B., J.P., B.M.W., and A.L.M.; Data analysis, P.D.B., I.P.-F., P.P.K., and C.M.B.; Writing, P.D.B., I.P.-F., and C.M.B.; Funding acquisition, J.A.C.; Resources, M.J.K., C.M.B., J.P., B.M.W., A.L.M., and J.A.C.; Supervision, P.D.B., I.P.-F., A.L.M., and J.A.C.

## Declaration of generative SI and SI-assisted technologies in the manuscript preparation process

During the preparation of this work, the author(s) used ChatGPT to enhance sentence clarity. The author(s) reviewed and edited the output as needed and take full responsibility for the content of the published article.

## STAR*METHODS

### KEY RESOURCE TABLE

| **REAGENT OR RESOURCE** | **SOURCE** | **IDENTIFIER** |
|---|---|---|
| **Antibodies** |  |  |
| Alexa Fluor 647 AffiniPure F(ab′)□ fragment goat anti-human IgG, Fcγ fragment specific | Jackson ImmunoResearch | Cat# 109-606-098; RRID: AB_2337899 |
| Cy3 AffiniPure goat anti-human serum IgA, α chain specific | Jackson ImmunoResearch | Cat# 109-165-011; RRID: AB_2337721 |
| **Biological samples** |  |  |
| Human Blood donor controls | This paper, NIH | **NA** |
| DM sera | This paper, Univ. Pittsburg | **NA** |
| IIM sera | This paper, NIAMS, NIH and Univ. of Barcelona | **NA** |
| SLE sera | This paper, NIAMS, NIH | **NA** |
| SSc sera | This paper, Western University | **NA** |
| SjD sera | This paper, NIDCR, NIH | **NA** |
|  |  | **NA** |
| **Critical commercial assays** |  |  |
| HuProt Human Proteome Microarray, version 4.0 | CDI Labs | HuProt v4.0 |
| Lipofectamine 3000 | ThermoFisher Scientific | 11668019 |
| Renilla Luciferase Kit | Promega | E2820 |
| **Equipment** |  |  |
| GenePix 4000B microarray scanner | Molecular Devices | Model: GenePix 4000B |
| Hydroflex Plate Washer | Tecan | 30087531 |
| Tube Luminometer | Turner Scientific | 20/20 tube luminometer |
| Centro XS3 LB960 plate Luminometer | Berthold Technologies | LB 960 XS3 |
| **Cell lines** |  |  |
| Cos1 cells | **NA** | NA |
| **LIPS reagents** |  |  |
| Synthetic DNA | Twist Biosciences | NA |
| PBS 10X | Crystalgen | 221-133-10 |
| 5M NaCL | KD Medical | RGF-3270 |
| 1M Tris, Ph 7.4 | KD Medical | RGF-3340 |
| 2M MgCl | Quality Biological, Inc | 340-034-060 |
| Triton X100 | Alfa Aesar | J66624 |
| Protease Inhibitor Cocktail | Millipore-Sigma | 11836170001 |
| 96 Deep Well plate | ThermoFisher Scientific | 278806 |
| Microtiter plates | Crystalgen | 191-4381 |
| HTS Filter plates | Millipore-Sigma | MSBVN1B50 |
| Protein A/G beads | Thermo Scientific | 53133 |
| Microtiter plates | Crystalgen | 191-4381 |
| **Software** |  |  |
| GenePix Pro 7.0 | Molecular Devices | Version 7.0 |
| GraphPad Prism | GraphPad | GraphPad Prism 11 |

### RESOURCE AVAILABILITY

#### Lead Contact

Further information and requests for resources and reagents should be directed to and will be fulfilled by the lead contact, Peter D. Burbelo.

#### Materials availability

All LIPS plasmids used in this study are available from the lead contact with a completed materials transfer agreement.

#### Data and Code availability

● Analysis details are provided in STAR Methods. No original code was generated in this paper.
● Additional information required to reanalyze the data reported in this paper is available from the lead contact upon request.

### STUDY PARTICIPANT DETAILS

#### Patient characteristics

Based on the study by Dou et al.^8^, we assembled a cohort of patients with DM, SLE, SSc, SjD, and healthy blood donor controls. SjD was included as a female-predominant autoimmune disease characterized by oral and ocular dryness and a female-to-male prevalence ratio of approximately 9:1. The main study cohort comprised 69 patients and 20 blood donor controls enrolled under Institutional Review Board–approved protocols at the National Institutes of Health, the University of Pittsburgh, Western University, Vall d’Hebron University Hospital (Barcelona), and Hospital Clinic (Barcelona). A second cohort, used for HuProt protein microarray analysis, comprised 28 sera from patients with IIM. All patients fulfilled established classification criteria for DM (n = 17), SLE (n = 19), SSc (n = 19), or SjD (n = 14). Because the four DM patients evaluated by Dou et al. were anti–TIF1-γ–positive, all DM samples included in this study were selected to be anti–TIF1-γ–positive, as confirmed by line blot immunoassay. For the SjD cohort, participants were selected to be representative of the broader disease population, with 70% testing positive for anti-SSA autoantibodies.

### METHODS DETAILS

#### Luciferase Immunoprecipitation Systems antigens

The LIPS fluid-phase immunoassay uses recombinant chimeric full-length or partial protein fused to luciferase.^17^ For these immunoassays, custom-made mammalian expression plasmids were generated to express *Renilla* luciferase fusion proteins using the pREN2 vector and then transfected to produce fusion proteins.^38^ Several of the LIPS assays used in the current study have been described previously and demonstrated high sensitivity and specificity, including for TRIM21/Ro52 ^39^, SNRNP70/U1-70K ^39^, TRIM33/TIF1-γ ^40^, TOP1/SCL70 ^33^ and AARS1/PL12.^22^ Additional new plasmid constructs were generated for established autoantibody targets, including SAE1^27^, CCAR1^29,30^ along with 11 reported XIST-associated target proteins. Both full-length and large protein fragments were constructed either using synthetic DNA (TWIST Biosciences) or amplified from cDNA clones using PCR-adapted primers and cloned into pREN2. The corresponding GenBank accession and exact amino acids (aa) regions used for the target proteins are listed as follows: SAE1 (NP_005491.1; aa 2–346), CCAR1 (NP_060707.2; aa 2–326), CCAR2 (NP_001380926.1; aa 2-303 and 539-923), PTBP2 (NP_0012879181.1; aa 2–552), SAFB (NP_001188267.1; aa 2-594), RALY (NP_057951.1; aa 2–306), HNRNPK (NP_001305117.1; aa 2–463), HNRNPUL2 (NP_001073027.1; aa 437–747), HMGB1 (NP_001300821.1; 2-215), DDX39B, (NP_004631.1; aa 2-428), RNF40 (NP_001273501.1; aa 2-631), XPO5 (NP_065801.1; aa 2-583 and 631-1204) and ZFR (NP_057191.2; aa 725-1074). All cDNAs for the antigens were cloned in-frame between *BamHI* and *XhoI* sites in the pREN2 vector. DNA for each plasmid construct was then prepared (Qiagen) and the correct sequence in each plasmid was confirmed by DNA sequencing.

#### Luciferase Immunoprecipitation Systems (LIPS) Methodology for Measuring Autoantibodies

The LIPS assays utilize recombinant autoantigen-luciferase fusion protein utilized in an immunoprecipitation assay.^41^ To generate the needed recombinant luciferase-antigen fusion protein, 3 μg of the various recombinant plasmids were transfected into Cos1 cells using Lipofectamine 3000 (Invitrogen). Forty-eight hours later lysates were harvested from transfected cells, by rinsing adherent cells once with PBS and scraping the cell layer in 1.5 ml of cold lysis buffer A (20 mM Tris pH 7.5, 150 mM NaCl, 5 mM MgCl□, 1% Triton X-100, supplemented with protease inhibitors (Millpore-Sigma). Lysates were centrifuged twice at 13,000 × g to remove debris and the clarified supernatants were employed directly without further purification. Luciferase activity in the lysates was measured using a Turner Scientific 20/20 tube luminometer with a coelenterazine substrate (Renilla Luciferase Assay System, Promega, Madison, WI). The LIPS assays performed in the current study were used to detect IgG autoantibodies against the various protein targets and performed in a similar way as previously published studies. For antibody testing, a master plate using a deep-well 96-well plate (ThermoFisher Scientific) was first prepared by diluting serum samples 1:10 in assay buffer A containing 0.001% bromophenol red as a tracking dye. For autoantibody testing, separate working plates contained 40 µl buffer A buffer A (20 mM Tris pH 7.5, 150 mM NaCl, 5 mM MgCl, 1% Triton X-100), 10 µl of the diluted serum (equivalent to 1 µl neat serum), and 50 µl of 1 × 10 LU of the *Renilla*-luciferase fusion proteins. Sera and luciferase extract protein extracts were incubated for one hour on a rotary shaker. Next, 7 µl of a 30% suspension of Ultralink Protein A/G beads (Thermo Scientific) in PBS was dispensed into each well of a 96-well HTS filter plate (Sigma-Millipore). The 100-µl antigen–antibody reaction mixture from each well of the working plate was then transferred into the wells of the filter plate containing the protein A/G beads and incubated for additional 1 hour at room temperature on a rotary shaker. Bound immune complexes were washed on a vacuum manifold using an automated plate washer (Tecan HydroFlex). Following the final wash, luminescence was measured as light units (LU) using a Berthold LB 960 Centro microplate luminometer (Berthold Technologies, Bad Wildbad, Germany) with 50 microliters per well of coelenterazine substrate (Renilla Luciferase Assay System, Promega). In some cases, known seropositive patient controls samples were tested in parallel for LIPS detection of TRIM21, SNRNP70, TOP1, SAE1, and AARS1 autoantibodies.

#### Autoantibody screening by whole human protein microarray

HuProt analysis^42^ was used to screen sera from idiopathic inflammatory myopathy (IIM) patients positive for distinct myositis autoantibodies, including anti-Mi-2 (n = 3), anti-TIF1γ (n = 3), anti-NXP2 (n = 3), anti-MDA5 (n = 3), anti-SAE (n = 2), anti-Jo-1 (n = 3), anti-HMGCR (n = 3), anti-SRP (n = 3), anti-NT5c1a (n = 3), and anti-Ku (n = 2). Autoantibody groups represented by fewer than two samples were excluded from validation.

Samples were profiled using a whole-human-protein microarray containing approximately 21,000+GST-unique full-length proteins and covering ∼85% of the human proteome (HuProt v4.0, CDI Labs). The protocol was performed according to the manufacturer’s instructions with modifications essentially as described.^43^ For each protein spot, median fluorescence intensity was background-subtracted, normalized with variance-stabilizing normalization, cube-root transformed and *z*-scored within each array. Protein-specific *z*-scores were then compared with the corresponding distribution generated from healthy control sera (n = 42), according to a previously published method.^43^ For graphical representation, only protein reactivities with *z*-scores exceeding one-half of the maximum z-score observed across all autoimmune samples were displayed.

#### Bioinformatic analysis of SSc autoantibody data

As an additional approach to evaluating XIST-proteins as important autoantibody biomarkers, we used existing SSc autoantibody profiling data reported by Matsuda et al.^31^ This SSc autoantibody data was generated using a wet array immunoassay technology, which uses full-length proteins expressed by an *in vitro* transcription/translation system, producing epitope-tagged proteins that are captured in solution to test for autoantibodies.^44^ This technology has demonstrated high diagnostic performance and was validated in several autoimmune diseases.^44–46^ For our comparative analysis, SSc autoantibody data was assembled from the supplemental material of Matsuda et al ^31^ and compared with the SSc autoantibody peptide-array data reported by Dou et al., 2024.^8^

#### Data and Statistical Analysis

GraphPad Prism and *R* were used to plot data. For each LIPS assay, the cutoff for seropositivity was defined as the mean plus three standard deviations of the healthy blood donor controls, except for TRIM21/Ro52, in which a previously described cut-off value of 80,000 LU was used^47^. Fisher’s exact test was also used to determine the statistical significance of the difference in prevalence of anti-XIST antibodies in the different patient groups versus blood donors.

**Supplemental Figure 1.**
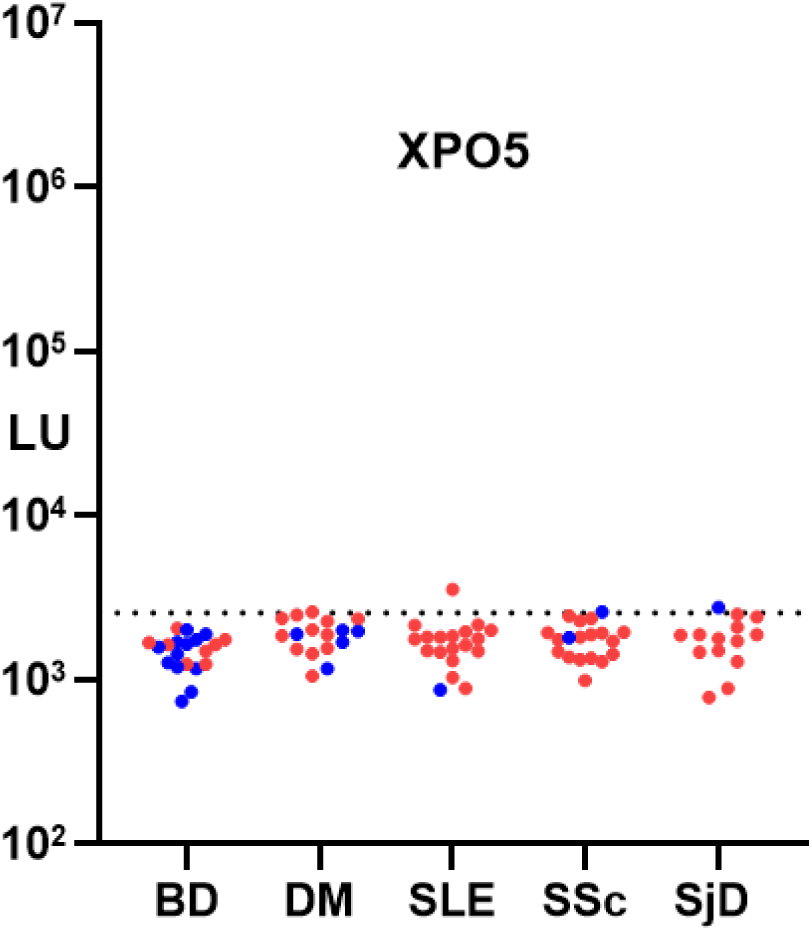
LIPS evaluation of the N-terminus of the XPO protein for autoantibodies. A protein fragment of the XPO5-N-terminus was tested by LIPS. Autoantibody levels are expressed as light units (LU) and plotted on a log10 scale. Dashed lines indicate the cutoff values for seropositivity, defined as the mean plus 3 standard deviations of the blood donor controls. No statistically significant difference in autoantibody prevalence in the different patient groups versus blood donors were detected.

